# Synonymous variants alter splicing, RNA structure and miRNA binding in ALS genes

**DOI:** 10.64898/2026.11.30.26368931

**Authors:** Udhaya Bharathy Saravanan, Deepthi Krishnapilla Mohanakumari, Karthika Rajeeve, Rajeeve Sivadasan

## Abstract

Synonymous variants account for about one in five single-nucleotide variants reported in ClinVar for amyotrophic lateral sclerosis (ALS) genes, and most are classified benign without functional testing. We curated 344 synonymous variants of uncertain or conflicting significance across 21 ALS genes and scored their predicted effects on splicing, mRNA structure and microRNA binding on four prediction axes. Forty-one variants (12%) reached the medium or high tier. All three variants tested in minigene assays reduced exon inclusion: FUS c.192A>G by 51.0 percentage points (PSI 78.0 versus 27.0%, unpaired t-test, t = 5.056, df = 4, P = 0.0072, n = 3), NEK1 c.642G>A by 34.8 points (66.7 versus 31.9%, t = 3.839, df = 4, P = 0.019, n = 3) and DCTN1 c.3759G>A by 44.2 points (74.3 versus 30.1%, t = 4.192, df = 4, P = 0.014, n = 3), the last despite a SpliceAI score of 0.01. Post-mortem RNA-seq from 468 people carried only one of the 41 high-impact variants because these variants are rare; the cohort served as context rather than as the test. Of the variants tested, NEK1 c.642G>A is the only one for which computational prediction, allelic imbalance in patient brain RNA, and experimental exon skipping in the minigene assay all converge; we therefore consider it the strongest candidate for functional follow-up among the variants examined here.

## Introduction

Amyotrophic lateral sclerosis (ALS) is a progressive and invariably fatal disease of upper and lower motor neurons. Median survival from symptom onset is two to three years, with most deaths from respiratory failure. About 85–90% of cases are sporadic. Nevertheless, genetic factors account for a large part of ALS risk, with a heritability of about 65% in twin studies^2^, and variants in known ALS genes explain only part of this genetic risk^1,2^.

Synonymous single-nucleotide variants (SNV) change a codon without changing the encoded amino acid. Clinical frameworks therefore treat them as benign unless a splicing effect is predicted (ACMG/AMP criterion BP7)^39^. This default is increasingly difficult to justify because synonymous variants can alter splice-site strength and exonic splicing regulatory elements, change mRNA secondary structure and translation kinetics, and create or destroy microRNA sites in the coding sequence^3,5^. The benign label is also applied unevenly: in a pilot of nine laboratories, only 34% of variants received the same class before consensus discussion^12^. Evidence from cancer points the same way. In a pan-cancer analysis of more than 650,000 synonymous mutations, these mutations were depleted at exon ends, were in some cases recurrent and changed the expression and mRNA structure of cancer genes such as KRAS^4^. No comparable analysis has been done for ALS or for other neurodegenerative diseases.

Several ALS genes act directly in RNA metabolism. FUS^15^ and TARDBP^16^ encode RNA-binding proteins, and SETX encodes the RNA–DNA helicase senataxin^19^. MicroRNAs also regulate ALS-relevant transcripts, including the neurofilament genes NEFM and NEFH^11^. For other genes, such as NEK1, loss-of-function variants confer ALS risk^6^, so a reduced output from one allele may be enough. A synonymous variant that lowers expression of one allele of such a gene could therefore contribute to disease without any change in the protein sequence.

Which synonymous variants in ALS genes have a functional effect is unknown. In particular, it is not known how many remain unresolved, which are predicted to matter, whether they occur in patients and change allelic expression in ALS patient brain tissue at appreciable frequency, and whether the predicted splicing changes can be confirmed experimentally — none of these questions has been addressed systematically. Here we addressed each question with a separate line of evidence: ClinVar curation, prediction across four mechanisms, allele-level genotyping in patient brain RNA-seq and minigene splicing

## Results

### Synonymous variants are a large and unresolved class in ALS genes

To define the size of the problem, we first examined all SNVs listed in ClinVar for 21 ALS-associated genes (16,371; Fig. 1a). Synonymous variants were the second-largest class (3,524; 21.5%) after missense variants (7,994; 48.8%), just ahead of intronic variants (3,259; 19.9%). These proportions reflect what has been submitted to ClinVar, largely from clinical gene panels, and not the frequency of each class in patients. The clinical classification of synonymous variants differed sharply from that of other coding variants (Fig. 1b). Of the 921 SNVs classified pathogenic or likely pathogenic across these genes, only 2 (0.2%) are synonymous, whereas 3,145 synonymous variants (89%) are classified benign or likely benign, in line with the BP7 default. The remaining 346 are of uncertain significance (VUS; 134) or have conflicting interpretations (212) (Fig. 1c), and these are the subject of this study.

**Fig. 1.**
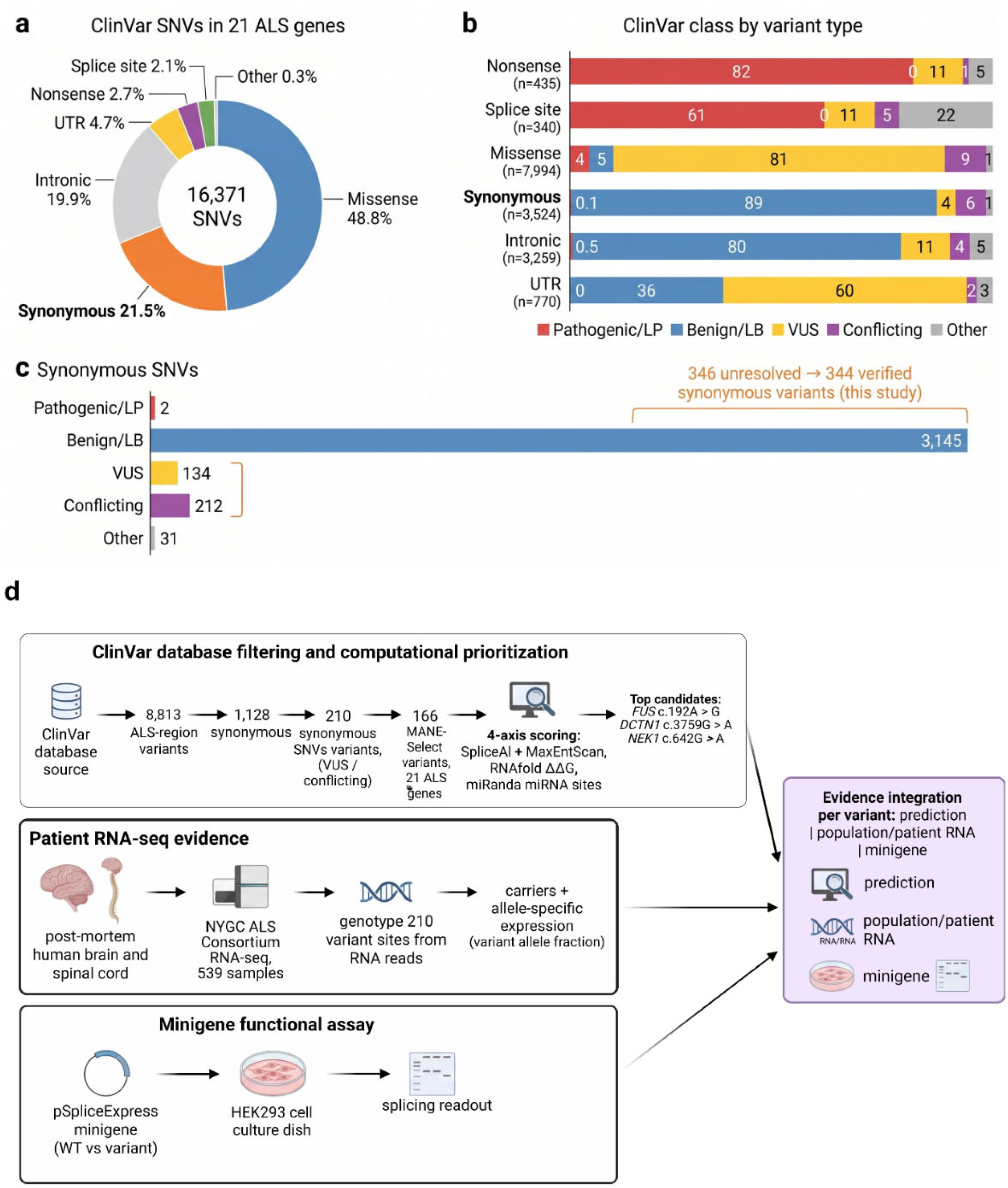
| Synonymous variants in ALS genes and the study framework. (a) ClinVar SNVs in 21 ALS genes by molecular consequence (n=16,371). (b) Clinical classification within each consequence class; numbers in bars are percentages. (c) Classification of the 3,524 synonymous SNVs; mapping VUS and conflicting SNVs to MANE Select transcripts gave 344 verified synonymous variants for this study. (d) The four-tier framework: curation, prediction, observation in patient brain RNA-seq and minigene testing, integrated per variant. Panel d created with BioRender.com.

ClinVar consequence labels depend on the transcript used. We therefore mapped every VUS or conflicting SNV in these genes to the MANE Select transcript^40^ and translated the reference and variant codons. This identified 344 synonymous variants on MANE Select across 20 of the 21 genes (none in HNRNPA1; Supplementary Data 1, Supplementary Table 2). All subsequent analyses use this set and the four-tier framework shown in Fig. 1d.

### Splicing prediction identifies a small group of high-impact variants

We next asked which of these variants are predicted to affect splicing. SpliceAI^7^ predicted splice disruption (Δ score ≥0.5) for 36 variants (10.5%), 15 of them with scores ≥0.8 (Fig. 2a). The highest scores were for ALS2 c.4368G>T (1.00), FIG4 c.183A>G and FUS c.192A>G (0.99 each). Fifty-five variants lie within a canonical donor (9-mer) or acceptor (23-mer) site. For 13 of these, MaxEntScan^8^ predicted a loss of splice-site strength of at least 3 units, the largest for NEK1 c.1911G>A (−9.0), DCTN1 c.279G>A and FIG4 c.1434G>A (−7.5 each) (Fig. 2b). SETX c.5949G>A, at the last nucleotide of its exon, combined a SpliceAI score of 0.85 with a donor loss of 3.4 units. The two measures were only weakly correlated (Spearman ρ = 0.23; Fig. 2g), as SpliceAI also captures effects outside the canonical sites.

**Fig. 2.**
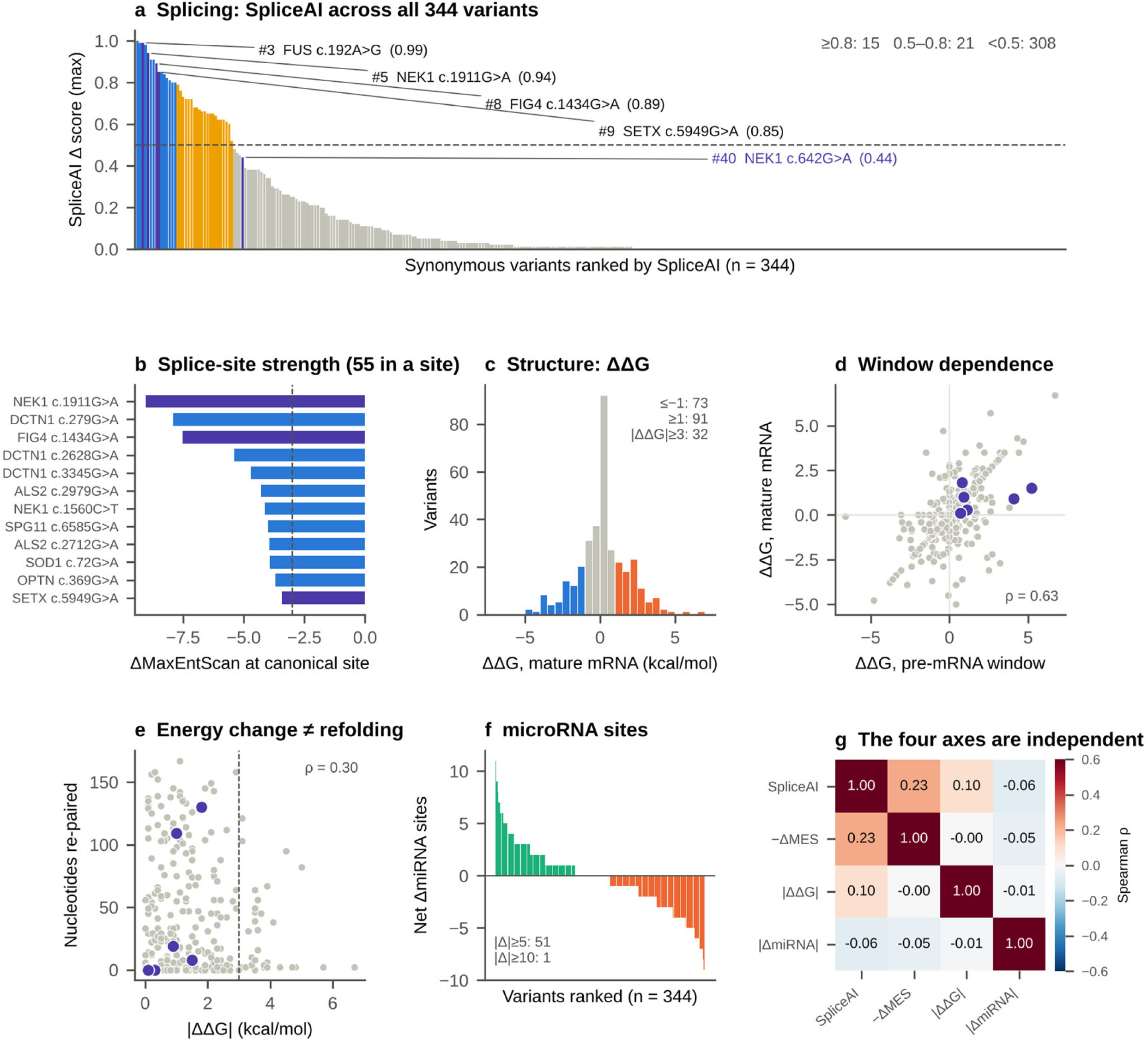
| Predicted effects of the 344 synonymous variants on splicing, mRNA structure and microRNA binding. (a) Maximum SpliceAI Δ score for all 344 variants, ranked; blue ≥ 0.8 (n = 15), amber 0.5–0.8 (n = 21), grey < 0.5; dashed line at 0.5; violet bars and labels mark the variants carried forward, with their rank. (b) The 12 largest losses of MaxEntScan strength at a canonical donor or acceptor, among the 55 variants located in a canonical site; dashed line at −3 units. (c) Distribution of ΔΔG (RNAfold, 201-nt window of the mature mRNA); blue ≤ −1 kcal/mol, orange ≥ 1, grey in between. (d) ΔΔG in the unspliced pre-mRNA window against the mature-mRNA window. (e) Number of nucleotides that change pairing partner against |ΔΔG|; dashed line at 3 kcal/mol. Large energy changes often alter only one base pair, and some small ones refold much of the window. (f) Net change in predicted microRNA sites (miRanda, miRBase 22, 2,656 human mature microRNAs) per variant, ranked. (g) Spearman correlation between the four prediction axes, showing that each captures a different property. Violet points in (d) and (e) are the variants carried forward

### Large folding-energy changes rarely remodel mRNA structure

To estimate effects on mRNA structure, we computed the change in folding free energy (ΔΔG) between variant and reference alleles in a 201-nucleotide window of the mature mRNA^9^. ΔΔG was centred on zero. Seventy-three variants stabilised the window by ≥1 kcal/mol and 91 destabilised it by ≥1 kcal/mol, and 32 (9.3%) changed it by ≥3 kcal/mol (Fig. 2c). The choice of window affected the result, as ΔΔG in the unspliced pre-mRNA context correlated only moderately with the mature-mRNA value (ρ = 0.63; Fig. 2d). For example, FIG4 c.243A>G changes ΔΔG by −6.6 kcal/mol in the pre-mRNA window but by only −0.1 kcal/mol in the mature mRNA. Structural and splicing predictions were unrelated (ρ = −0.05; Fig. 2g).

However, a change in folding energy does not by itself mean that the RNA adopts a different fold. When we compared the predicted wild-type and variant structures base by base, the number of nucleotides that change pairing partner was only weakly related to |ΔΔG| (ρ = 0.30; Fig. 2e). Of the 32 variants with |ΔΔG| ≥3 kcal/mol, 14 change the pairing of four nucleotides or fewer; in these cases the variant adds or removes a single base pair within an otherwise unchanged stem. This applies to four of the five variants with the largest ΔΔG, including SPG11 c.6561G>A (+6.7 kcal/mol) (Supplementary Fig. 5). The exception is SETX c.5283A>G (−5.0 kcal/mol), which refolds 82 nucleotides of the window. In contrast, some variants with small ΔΔG are predicted to refold much of the window, including NEK1 c.642G>A (+1.8 kcal/mol, 130 nucleotides) and DCTN1 c.3759G>A (+1.0 kcal/mol, 109 nucleotides), whereas FUS c.192A>G changes neither energy nor fold (Supplementary Fig. 3). We therefore report both measures, and treat both as predictions from a single minimum-free-energy structure.

### MicroRNA site changes are modest and independent of splicing

To test whether the variants alter microRNA targeting, we ran miRanda¹⁰ with all 2,656 human mature microRNAs in miRBase 22⁴². The net change in predicted sites per variant was small (Fig. 2f). Fifty-one variants changed by at least five sites, and only one by ten or more (SPG11 c.4137A>G, +11). SPG11, VCP, SQSTM1 and NEK1 showed the widest range per gene. MicroRNA changes were unrelated to splicing prediction (ρ = 0.05; Fig. 2g). NEK1 c.642G>A, which we return to below, gains only three predicted sites.

### Few variants are predicted to act through more than one mechanism

We then combined the four axes into a composite score of 0–9 points (Methods). Most variants scored on one axis or none: 114 scored on no axis, 157 on one, 64 on two and 9 on three (Fig. 3a). Nine variants (2.6%) reached the high tier (≥5 points), 32 (9.3%) the medium tier, 189 the low tier and 114 the minimal tier (Fig. 3b). All nine high-tier variants combine a strong SpliceAI score with a second axis. FIG4 c.1434G>A and SETX c.5949G>A ranked highest (6 points each), followed by NEK1 c.1911G>A, VCP c.1359G>A, SOD1 c.72G>A, FIG4 c.1728A>G, ALS2 c.2979G>A, CHCHD10 c.276T>A and SPG11 c.4806G>A (Fig. 3a,c). FUS c.192A>G falls in the medium tier, because its signal comes from SpliceAI alone.

**Fig. 3.**
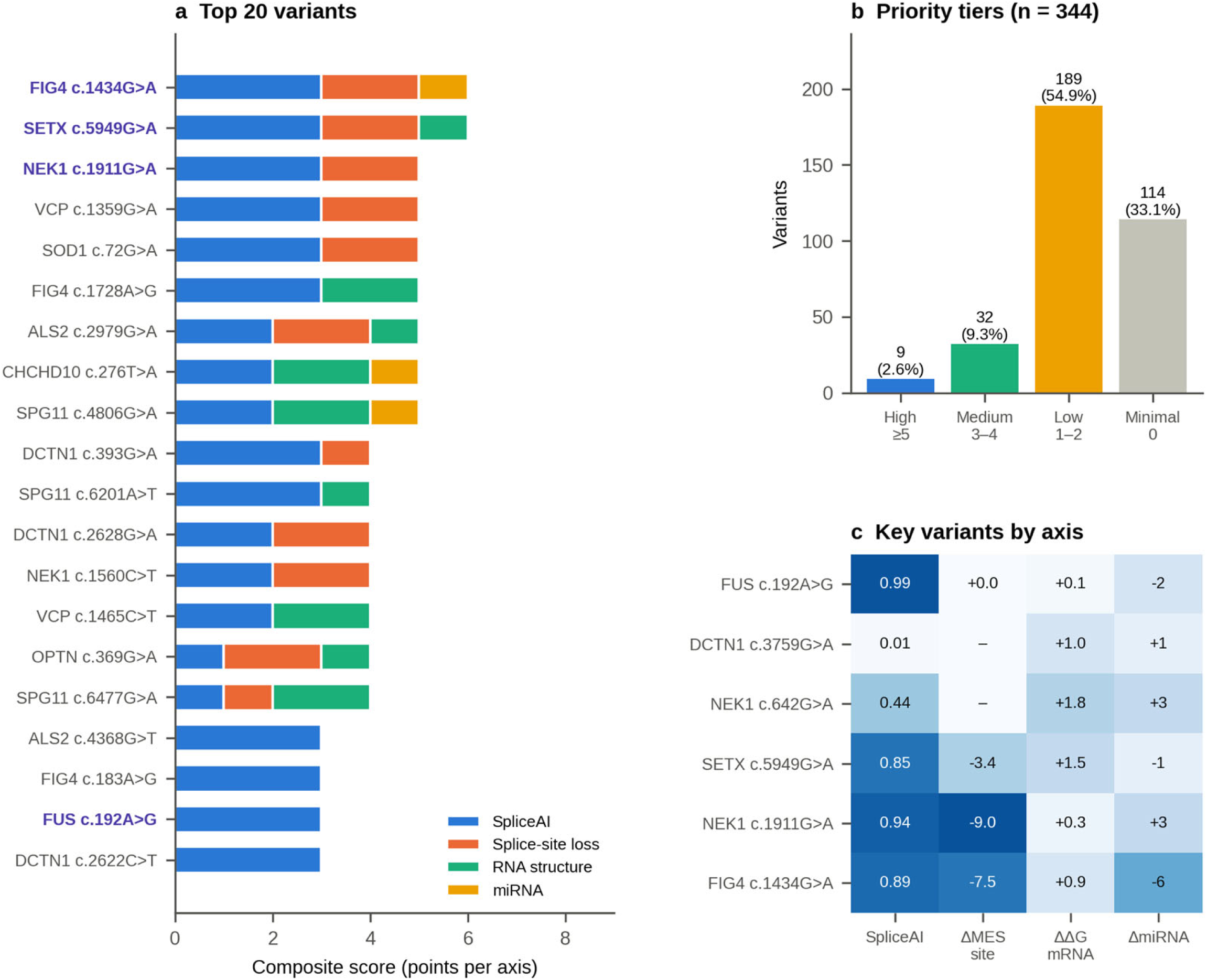
| Composite score and priority tiers. (a) Top 20 variants by composite score, coloured by the points contributed by each axis; key variants in purple. (b) Priority tiers across 344 variants. (c) Axis values for key variants; shading scales with magnitude; ‘–’ indicates that the variant is not in a canonical splice site.

In ClinVar, these variants are reported across the neurodegenerative spectrum rather than for ALS alone: 202 of the 344 (58.7%) are reported for ALS or motor neuron disease, and most are also reported for at least one other condition (Supplementary Fig. 2).

### Prediction and patient RNA point to different variants

To test whether these variants occur in ALS patients, we genotyped all 344 sites directly from RNA-seq reads of 539 post-mortem CNS samples from the NYGC ALS Consortium^35^ (GSE137810). Several donors contributed more than one sample, and 53 samples had no donor identifier. To count people rather than samples, we genotyped 82 informative common SNPs in the same genes in every sample and merged samples whose genotypes agreed at ≥97% of shared sites. All 63 sample pairs already known to come from one donor agreed at ≥90% (median 100%), whereas unrelated pairs agreed at a median of 49%. Together, the samples came from 468 people (328 ALS, 31 ALS-FTD, 109 controls). Four controls appear in both sample sets (Supplementary Table 4). From here on, all counts are per person.

Of the 344 variants, 340 had usable coverage (≥10 reads in at least half of samples), so absence of a variant reflects absence from the cohort rather than missing data (Fig. 4a). Only 28 variants were carried, by 78 people (64 ALS or ALS-FTD, 14 controls) (Fig. 4a,c). All 28 have conflicting ClinVar interpretations, and none of the 132 synonymous VUS was carried (Fig. 4b). Of the 41 medium– and high-tier variants, only SPG11 c.7023C>T (SpliceAI 0.26) was carried. None of the 36 variants with SpliceAI ≥0.5 was carried, although 35 of them were covered; median depth for the high-tier variants ranged from 28 to 423 reads (for example, SOD1 c.72G>A, 423 reads; SETX c.5949G>A, 84 reads). Most carried variants had minimal (14) or low (13) scores.

**Fig. 4.**
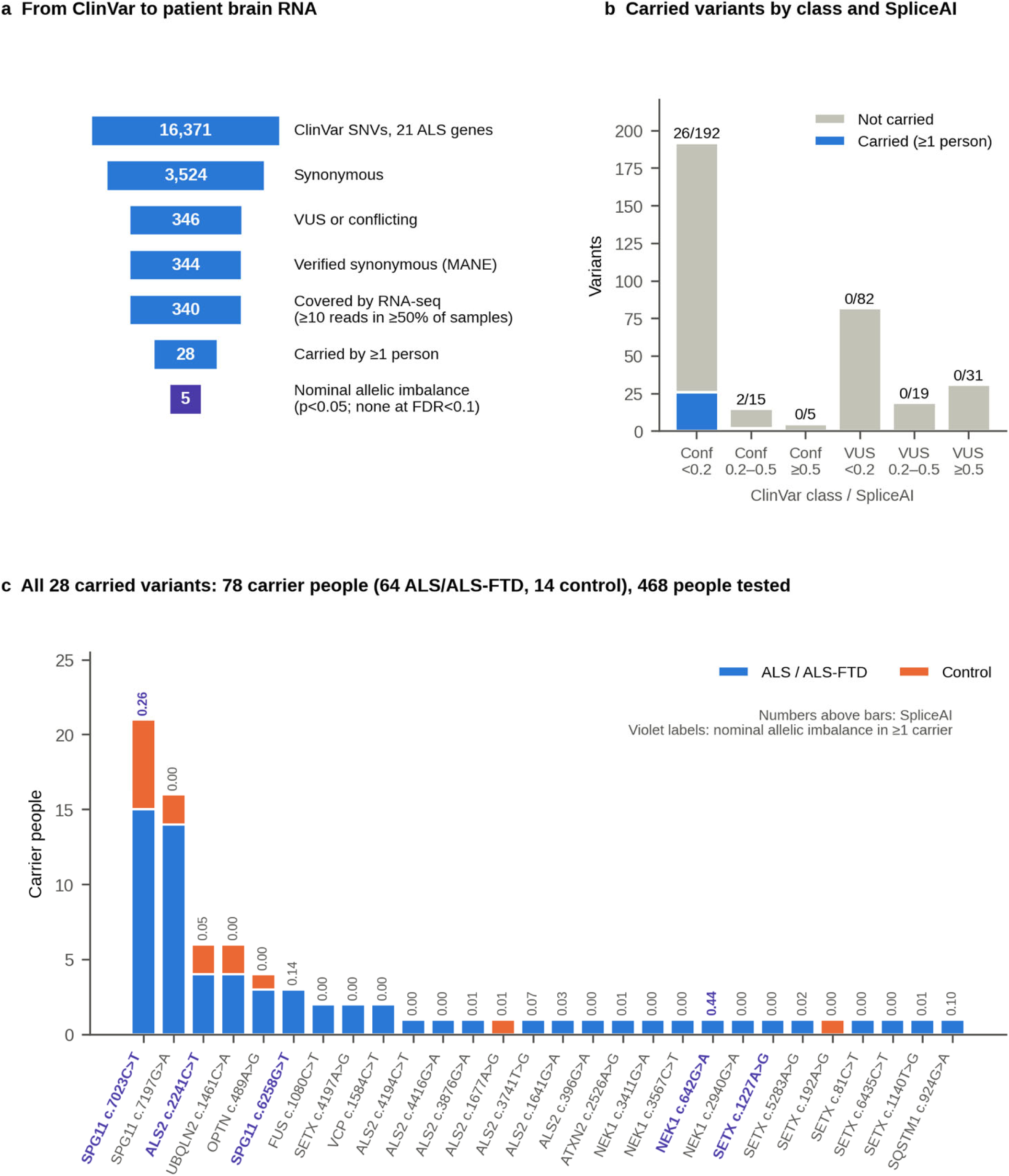
| Synonymous ALS variants in patient brain RNA-seq. (a) From ClinVar to patient RNA: number of variants at each step (bar width log-scaled). (b) Carried (blue) and not carried (grey) variants by ClinVar class and SpliceAI score; labels give carried/total. (c) Carrier people for each of the 28 carried variants by diagnosis (78 people; 468 tested). Numbers above bars are SpliceAI scores; violet labels mark variants with nominal allelic imbalance in at least one carrier. Carrier counts are descriptive and are not a test of association.

The most frequent carried variants, SPG11 c.7023C>T (21 people) and SPG11 c.7197G>A (16 people), were present in both patients and controls. ALS2 c.1677A>G, which had been counted in four control samples, comes from a single control donor. Four of six UBQLN2 c.1461C>A carriers were called homozygous. All four are male, as expected for hemizygosity at this X-linked locus, and the two heterozygous carriers are female. Carrier frequencies agreed only moderately between the two sample sets after removal of shared donors (ρ = 0.33 across 340 variants), as expected for sparse counts.

The larger number of ALS carriers reflects the larger number of ALS samples and is not evidence of association.

For the variants ranked highest by prediction, therefore, patient RNA-seq can neither confirm nor refute the predicted effects.

### Variants predicted to disrupt splicing are depleted in population databases

When a variant is absent from our cohort, two explanations are possible: selection has constrained it in the germline, or the cohort is too small to observe it at the relevant frequency. To distinguish these, we retrieved population allele frequencies for all 344 variants from gnomAD v4^47^ (730,947 exomes; up to 1,461,894 alleles on autosomes). Variants with a SpliceAI score of at least 0.5 were absent from gnomAD three times as often as the remainder (11 of 36 versus 38 of 308; odds ratio 3.13, P = 0.009, Fisher’s exact test) and, when present, segregated at about a sevenfold lower frequency (median allele frequency 2.1 × 10⁻⁶ versus 1.4 × 10⁻⁵; P = 2.4 × 10⁻⁵, Mann-Whitney U test, one-sided) (Fig. 5a). Only 1 of the 36 reached an allele frequency of 0.001, compared with 13 of the remaining 308. At the maximum allele number, absence corresponds to a frequency below 2.1 × 10⁻⁶, so a variant at this frequency is not expected in a few hundred donors.

**Fig. 5.**
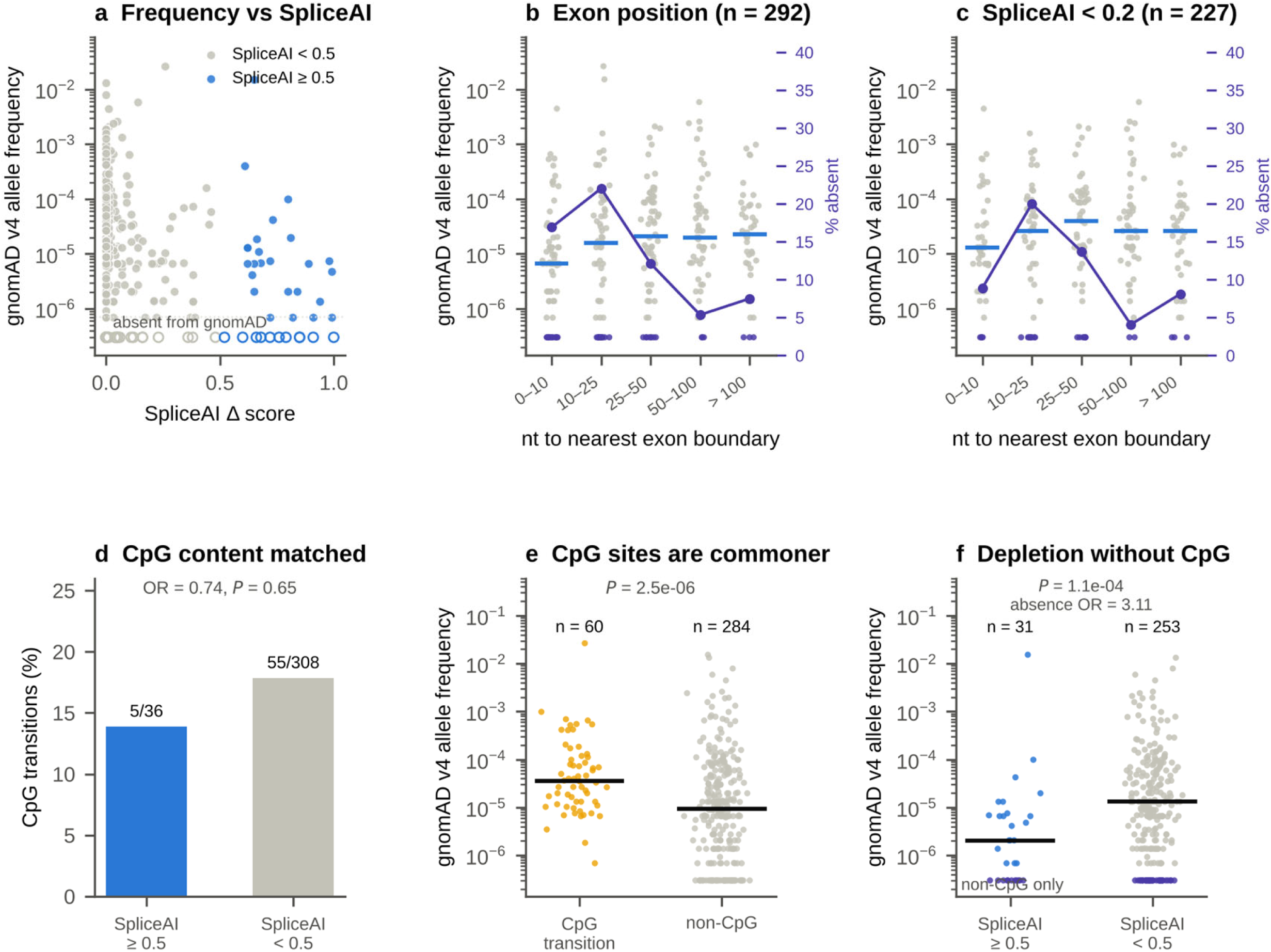
| Synonymous variants predicted to disrupt splicing are depleted in the general population. (a) gnomAD v4 allele frequency against SpliceAI Δ score for the 344 variants; blue, SpliceAI ≥ 0.5 (n = 36); grey, < 0.5 (n = 308). Open circles below the dotted line are variants absent from gnomAD, plotted at an arbitrary floor. (b) Allele frequency by distance to the nearest exon boundary for variants in internal exons (n = 292); grey points are variants present in gnomAD and violet points those absent, blue bars are medians, and the violet line is the percentage absent (right axis). (c) As in (b), restricted to variants with a SpliceAI score below 0.2 (n = 227). (d) Percentage of CpG transitions in each SpliceAI group. (e) Allele frequency of CpG transitions and other substitutions; bars are medians. (f) Allele frequency by SpliceAI group among non-CpG variants only; violet points are variants absent from gnomAD. Panels d–f show that the depletion is not explained by mutational opportunity. Statistics are Fisher’s exact tests for absence and one-sided Mann-Whitney $U$ tests for frequency

Mutational opportunity does not account for this difference. C>T transitions at CpG sites occur at elevated frequency genome-wide because spontaneous deamination of 5-methylcytosine converts cytosine to thymine^48^. Mutation rates also vary with the local sequence context^49^. In our set, CpG variants were indeed commoner in the population (median allele frequency 3.6 × 10⁻⁵ versus 9.3 × 10⁻⁶; P = 2.5 × 10⁻⁶). However, the two SpliceAI groups contained similar proportions of CpG transitions (5 of 36 versus 55 of 308; odds ratio 0.74, P = 0.65), and the depletion was unchanged when CpG sites were excluded (31 versus 253 variants; P = 1.1 × 10⁻⁴, absence odds ratio 3.11, P = 0.010) (Fig. 5d–f).

The same depletion follows the position of a variant within its exon. Restricting to internal exons, the distance from a variant to the nearest exon boundary correlated with its population frequency (ρ = 0.20, P = 6 × 10⁻⁴, n = 292). Variants within 25 nucleotides of a boundary were absent from gnomAD 2.8 times as often as those further away (26 of 132 versus 13 of 160; odds ratio 2.77, P = 0.005) and segregated at lower frequency (P = 7 × 10⁻⁴) (Fig. 5b). This did not simply restate the splicing prediction, because it persisted among variants with a SpliceAI score below 0.2 (P = 0.023, n = 92 versus 135) (Fig. 5c).

These variants are therefore depleted in the general population. At these frequencies, they cannot appear in a cohort of a few hundred people, so their absence from the donors described above is expected and is not evidence that they are benign.

### Allele-specific expression is balanced in carriers

If a synonymous variant causes mis-splicing followed by nonsense-mediated decay, or otherwise lowers transcript stability, the variant allele should be under-represented in carrier RNA^37,38^. We therefore measured allelic balance in every heterozygous carrier with at least 30 reads (65 tests, two-sided binomial test against 0.5) (Fig. 6, Supplementary Table 1). Seven tests at five variants gave a nominal P < 0.05, and none survived correction across the 65 tests (Benjamini–Hochberg q ≥ 0.19)^46^. The deepest tests were balanced: both carriers of FUS c.1080C>T (variant allele fraction, VAF, 0.52 at 147 reads and 0.48 at 243 reads), who both have familial ALS with a C9orf72 expansion, and the single ALS carrier of the structural candidate SETX c.5283A>G (VAF 0.50 at 98 reads). At the observed depths, 60 of the 65 tests had at least 80% power to detect a threefold reduction of the variant allele (VAF 0.25), but only 22 had the power to detect a twofold reduction (VAF 0.33), so strong allelic loss is excluded in most carriers while modest effects are not.

**Fig. 6.**
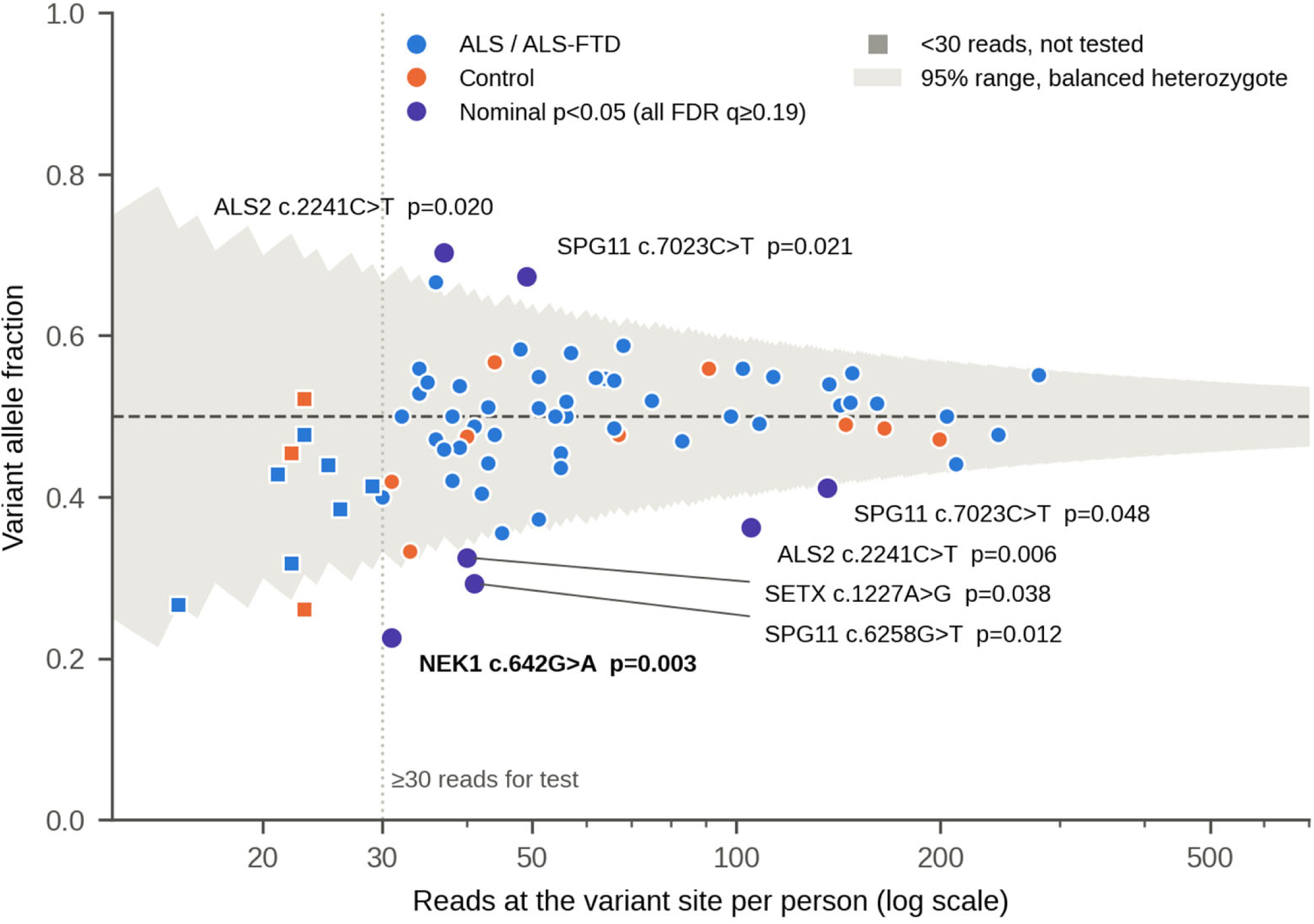
| Allele-specific expression in carriers. Variant allele fraction versus read depth for each heterozygous carrier (one point per person and variant). The grey band is the 95% range expected for a balanced heterozygote; the dashed line marks 0.5. Tests were performed only at ≥30 reads (dotted line); squares mark carriers below this depth. Violet points show nominal imbalance (two-sided binomial P < 0.05); none is significant after Benjamini–Hochberg correction across 65 tests (all q ≥ 0.19). Homozygous calls (four UBQLN2 c.1461C>A, one SPG11 c.7197G>A) are not shown.

The strongest of the nominal results was NEK1 c.642G>A, carried by one ALS patient with limb onset at 43 years, in whom 7 of 31 reads carried the variant allele (VAF 0.23, P = 0.003, q = 0.20). This variant has the highest SpliceAI score of any carried variant (0.44) and a large predicted refold (Fig. 2; Supplementary Fig. 3). The remaining nominal results were SPG11 c.6258G>T (VAF 0.29) and SETX c.1227A>G (VAF 0.32) in ALS carriers, and ALS2 c.2241C>T, whose two imbalanced carriers ran in opposite directions (VAF 0.36 and 0.70).

### Minigene assays show splicing effects, and NEK1 c.642G>A is supported by every line of evidence

To test whether the predictions hold in a cellular assay, we cloned genomic fragments spanning FUS c.192A>G, NEK1 c.642G>A and DCTN1 c.3759G>A into the pSpliceExpress minigene vector^13^. We introduced each variant by site-directed mutagenesis, transfected wild-type and variant constructs into HEK293T cells and compared their splicing by RT-PCR with vector-specific primers flanking the cloning site (Fig. 7a). RNA was reverse-transcribed with a gene-specific primer (pSE-Exon3-Rev) to enrich selectively for the pSpliceExpress transcript. All three variants produced a shift in the RT-PCR band pattern relative to the wild-type construct, with an increase in the skipped product and a corresponding decrease in the included product (Fig. 7b–d).

**Fig. 7.**
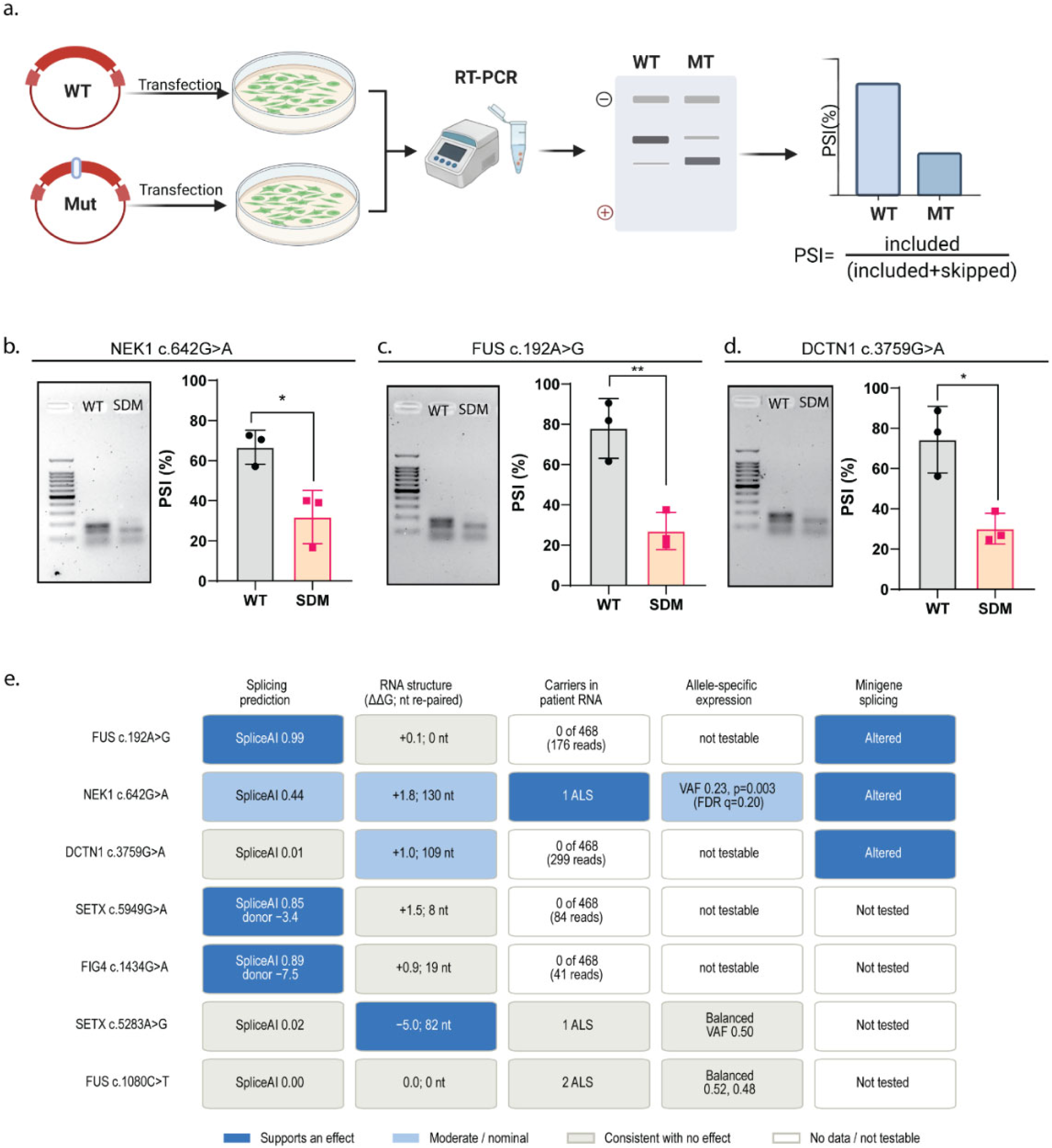
| Minigene splicing assays. (a) Assay design: wild-type and variant genomic fragments were cloned into pSpliceExpress and transfected separately; RT-PCR was performed with primers in the flanking constant exons and PSI calculated as inclusion band / (inclusion band + skipped band) × 100. The gel and PSI bar shown are illustrative. Created with BioRender.com. (b–d) RT-PCR gel images and PSI quantification (mean ± s.d., n = 3) for NEK1 c.642G>A (b), FUS c.192A>G (c) and DCTN1 c.3759G>A (d). NEK1: WT 66.7% vs SDM 31.9%, ΔPSI −34.8 percentage points, unpaired t-test, P = 0.019. FUS: WT 78.0% vs SDM 27.0%, ΔPSI −51.0 percentage points, t = 5.056, df = 4, P = 0.0072. DCTN1: WT 74.3% vs SDM 30.1%, ΔPSI −44.2 percentage points, t = 4.192, df = 4, P = 0.014. (e) Panel (e) summarises the evidence for the three minigene-tested variants, the two highest-scoring uncarried variants, and the two best-measured carried variants. FUS c.192A>G and DCTN1 c.3759G>A both alter splicing in the minigene assay but are absent from the cohort, so patient-level RNA evidence is not available for either. NEK1 c.642G>A is the only variant with convergent evidence across all four sources: a moderate SpliceAI score, a large predicted RNA refold, nominal allelic imbalance in one ALS carrier, and reduced exon inclusion in the minigene assay. FIG4 c.1434G>A and SETX c.5949G>A score highest by splicing prediction, with a nominal RNA structure signal for SETX c.5949G>A, but have not been tested functionally and are therefore prioritised for minigene assay. FUS c.1080C>T and SETX c.5283A>G are carried by ALS patients and have adequate RNA coverage, but allele-specific expression is balanced in both cases. Dark blue: supports an effect; light blue: moderate or nominal; grey: consistent with no effect; white: no data or not testable (‘0 of 468’: covered at the median depth shown but absent from all 468 individuals

FUS c.192A>G caused the largest effect. Wild-type PSI was 78.0% and fell to 27.0% in the variant construct (ΔPSI −51.0 percentage points; unpaired t-test, P = 0.0072, n = 3), confirming one of the three highest splicing predictions in the dataset (SpliceAI 0.99). NEK1 c.642G>A reduced PSI from 66.7% to 31.9% (ΔPSI −34.8 percentage points; P = 0.019, n = 3), consistent with the nominal allelic imbalance seen in the single patient carrier. DCTN1 c.3759G>A reduced PSI from 74.3% to 30.1% (ΔPSI −44.2 percentage points; P = 0.014, n = 3). This variant has a SpliceAI score of 0.01 and lies outside any canonical splice site, so its effect on splicing was not anticipated from the in silico analysis. The predicted 109-nucleotide refold of the pre-mRNA window (Supplementary Fig. 3) may disrupt an exonic splicing enhancer not captured by splice-site models.

We summarise the evidence across all four sources for all seven variants in Fig. 7e. NEK1 c.642G>A is the only one for which splicing prediction, allelic imbalance in patient brain RNA, and reduced exon inclusion in the minigene assay all point in the same direction.

## Discussion

Synonymous variants account for about one in five SNVs reported in ALS genes, and almost all are classified as benign without functional evidence. Of the 346 that remain unresolved, 41 (12%) are predicted to affect splicing, mRNA structure or microRNA binding to a meaningful degree, and all three variants tested in minigene assays altered splicing. Patient brain RNA shows which of these variants are actually present. The variants with the strongest predictions were absent in 468 people, and those that were present behaved neutrally, with nominal exceptions.

The data sources were designed for different purposes, so their disagreements need careful interpretation. The main one is that prediction and patient RNA identify different variants, which we do not consider a contradiction. The variants with the strongest splicing predictions are depleted in gnomAD, and a variant with an allele frequency below 2.1 × 10⁻⁶ would not be expected to appear among 468 people. Their absence from the cohort therefore reflects their rarity and does not show that they are benign. The variants common enough to be observed in patients have low scores, and their balanced expression is consistent with those scores. Patient RNA-seq can therefore check frequent variants, whereas rare ones need functional assays such as the minigene tests used here.

Why these variants are constrained is a separate question, and one our data cannot settle. ALS begins after reproductive age, so selection acting through ALS itself would be weak. These genes, however, also cause early-onset and recessive disease: 183 of the 344 variants (53%) are reported in ClinVar for a recessive condition, and every variant we classed as early-onset falls within that group. The conditions reported most often are SPG11-related hereditary spastic paraplegia type 11 (59 variants), SETX-related ataxia with axonal neuropathy type 2 (42) and the recessive NEK1 ciliopathy short-rib thoracic dysplasia (33), and 59 variants are reported for both an early-onset and an adult-onset condition (Supplementary Fig. 2, Supplementary Table 6). Constraint acting through those phenotypes would account for the depletion without requiring selection against ALS. An analogous pattern — fewer synonymous mutations near the internal boundaries of exons — was identified in a pan-cancer study of more than 650,000 synonymous mutations^4^ and attributed to selection on exonic splicing regulatory elements. The argument made here does not depend on which explanation is correct: what matters is that the variants are rare.

NEK1 c.642G>A is the one variant for which all sources point in the same direction, but each signal is modest. Its SpliceAI score is borderline, its predicted structural change is large in extent but small in energy, and its allelic imbalance rests on one carrier and does not survive correction for multiple testing. The minigene result is the most direct evidence. Because NEK1 loss-of-function variants are an established ALS risk factor^6^, a synonymous variant that lowers expression of one allele is a plausible risk variant. Confirmation will require an mRNA turnover experiment comparing wild-type and variant transcripts, with and without inhibition of nonsense-mediated decay, as well as additional carriers from whole-genome sequencing cohorts such as Project MinE^45^. With current microRNA annotation, the variant gains only three predicted microRNA sites, so splicing is the better-supported mechanism.

The FUS and DCTN1 results have two further implications. FUS c.192A>G is among the three highest-scoring splice predictions in the dataset and is now supported by a minigene assay. In contrast, the FUS synonymous variant actually carried in the cohort, c.1080C>T, is predicted neutral and was balanced in two carriers, both of whom also carry a C9orf72 expansion. Variants in the same gene can therefore differ sharply, and no gene-level conclusion should be drawn from either. DCTN1 c.3759G>A splices abnormally despite a SpliceAI score of 0.01. A low SpliceAI score should therefore not be used on its own to exclude a splicing effect of a synonymous variant, which bears directly on how criterion BP7 is applied^39^.

Several of the genes studied here link ALS to other neurodegenerative diseases. TARDBP, VCP, SQSTM1, OPTN, TBK1, C9orf72 and CHCHD10 are shared with FTD. TDP-43 inclusions, the neuropathological hallmark of most ALS cases, are also prominent in a subset of Alzheimer’s disease brains and are the defining feature of limbic-predominant age-related TDP-43 encephalopathy (LATE), a recently described disease entity^43,44^. In line with this overlap, the synonymous variants in our set are reported in ClinVar for FTD, ataxia, neuropathy and spastic paraplegia as well as for ALS (Supplementary Fig. 2). To test this directly, we genotyped the same 344 sites in fusiform-cortex RNA-seq from 289 people with Alzheimer’s disease or without dementia (GSE125583; 219 Alzheimer’s, 70 controls). Coverage was lower than in the ALS cohort (144 variants covered), but the pattern was the same (Supplementary Fig. 4). Eleven variants were carried, by 29 people. None of the 20 covered variants with SpliceAI ≥0.5 was carried, and the most frequent variants were the same as in ALS brains, at similar frequencies (SPG11 c.7023C>T in 5.4% of the Alzheimer’s cohort and 4.5% of the ALS cohort; SPG11 c.7197G>A in 2.5% and 3.4%). Across 168 variants covered in at least 100 people in both cohorts, carrier frequencies were correlated (ρ = 0.64), and recurrent variants were found in patients and controls of both diseases. Thus, the synonymous variants that can be observed in brain tissue are shared population variants rather than disease-specific ones, whereas the variants predicted to matter are rare in both diseases. A synonymous variant that alters splicing or expression of these genes could nonetheless be relevant beyond ALS, and the same approach can be applied to FTD and Alzheimer’s disease.

This study has several limitations. RNA-based genotyping detects only expressed alleles, so a variant that triggers strong nonsense-mediated decay could be under-called. Post-mortem CNS tissue reflects end-stage disease, and carrier numbers are too small for association testing. The composite score uses fixed thresholds rather than weights calibrated against known outcomes. RNA structure predictions come from a single minimum-free-energy fold of a local window and were not tested experimentally; chemical probing of the predicted refolds, for example in NEK1 c.642G>A, SETX c.5283A>G and DCTN1 c.3759G>A, is the next step. Finally, the minigene assay tests splicing outside the native genomic and cellular context.

Synonymous variants with high predicted impact in ALS genes are rare, and those tested here altered splicing in a cellular assay. They therefore cannot be resolved by prediction or cohort RNA alone. The tiered approach used here, from curation against current annotation and prediction across several mechanisms to allele-level observation in patient tissue and functional testing, maps onto the evidence categories of the ACMG/AMP guidelines^39^ and could be used to reclassify synonymous VUS. The scored dataset is available in ALSsynDB (Supplementary Fig. 1).

## Methods

### ClinVar survey and variant curation

The GRCh38 ClinVar VCF (file date 2026-10-04)^41^ was filtered to SNVs annotated to 21 ALS-associated genes: SOD1^14^, FUS^15^, TARDBP^16^, C9orf72^17,50^, ALS2^18^, SETX^19^, CHCHD10^20,21^, OPTN^22^, VCP^23^, TBK1^24^, MATR3^25^, UBQLN2^26^, HNRNPA1^27^, SQSTM1^28^, DCTN1^29^, FIG4^30^, VAPB^31^, SPG11^32^, SIGMAR1^33^, ATXN2^34^ and NEK1^6^. For the survey (Fig. 1a–c), variants were grouped by the first matching ClinVar molecular consequence (nonsense, splice site, missense, synonymous, UTR, intronic, other) and by clinical significance (pathogenic/likely pathogenic, benign/likely benign, VUS, conflicting, other). For the study set, SNVs classified as VUS or conflicting were mapped to the MANE Select transcript^40^ of each gene (GENCODE v44, GRCh38.p14); the reference base was checked against the genome, and the reference and variant codons were translated. Only variants that were synonymous on MANE Select were retained (344). An earlier extraction from an older ClinVar release (210 variants, 11 of them not synonymous) was re-analysed in parallel; SpliceAI scores agreed exactly for the 197 shared variants, whereas ΔΔG (ρ = 0.51), microRNA site change (ρ = 0.58) and the earlier composite score (ρ = 0.39) did not, and all values reported here come from the current analysis (Supplementary Table 2).

### Splicing, structure and microRNA analyses

SpliceAI 1.3.1^7^ maximum Δ scores (donor/acceptor gain/loss, ±50 nt, GRCh38 annotation) were computed for each variant. MaxEntScan^8^ scores were computed only when the variant lies inside the canonical donor (9-mer: 3 exonic + 6 intronic nucleotides) or acceptor (23-mer: 20 intronic + 3 exonic) of an exon of the MANE transcript; windows that do not contain a splice site were not scanned, because the creation or loss of a GT or AG dinucleotide in such windows produces large, artefactual score jumps. RNAfold (ViennaRNA 2.7.2)^9^ computed minimum free energy at 37 °C for a 201-nt window of the spliced MANE mRNA centred on the variant, in transcript orientation, and for the corresponding genomic (pre-mRNA) window; ΔΔG = MFE(variant) − MFE(reference). The number of nucleotides that changed pairing partners was counted by comparing the two minimum-free-energy structures, position by position. miRanda 3.3a^10^ with default thresholds was run on the mRNA windows against the 2,656 mature microRNAs annotated for human in miRBase release 22 (the human subset of the 48,860 mature sequences in that release)^42^; ΔmiRNA = sites(variant) − sites(reference).

### Composite score and disease co-reporting

Each axis contributed points: SpliceAI ≥0.8 = 3, ≥0.5 = 2, ≥0.2 = 1; canonical splice-site loss ≥3 MaxEntScan units = 2, ≥1 = 1; |ΔΔG| (mature mRNA) ≥3 kcal/mol = 2, ≥1 = 1; |ΔmiRNA| ≥10 = 2, ≥5 = 1 (maximum 9). Tiers were high ≥5, medium 3–4, low 1–2 and minimal 0. ClinVar condition fields were assigned to nine categories by keyword matching, counting each variant in every applicable category.

### Patient RNA-seq data

RNA-seq of post-mortem CNS tissue from the NYGC ALS Consortium^35^ (GEO SuperSeries GSE137810) was analysed on the RGCB Darwin server. Set B (210 samples) was aligned in full with STAR 2.7.11b^36^ to GRCh38.p14 with GENCODE v44. Set C (329 samples) was processed with a targeted approach: reads were filtered with BBDuk (k=31) against exons of the variant genes extended by 50 bp and aligned with STAR; ATXN2 was not included in the targeted regions.

### Sample identity

To identify samples from the same person, common SNVs (population allele frequency 0.15–0.85 in ExAC, ESP or 1000 Genomes, as annotated in ClinVar) in the same genes were genotyped in every BAM (217 candidate sites; 82 informative, with ≥10 reads in ≥50 samples and more than one genotype). Genotypes were called as reference (VAF <0.1), heterozygous (0.2–0.8) or homozygous variant (>0.9). Pairwise concordance was computed over sites called in both samples (≥20 sites). Samples were merged into one person when they shared a donor identifier or had concordance ≥0.97; pairs between 0.90 and 0.97 were not merged, because five of seven such pairs were discordant at a rare carried variant and four differed in diagnosis (Supplementary Table 4).

### RNA-based genotyping and allele-specific expression

Reference and variant read counts at the 344 sites were obtained per BAM with Rsamtools pileup (base quality ≥20, mapping quality ≥20, duplicates removed). A site was called when depth was ≥10; heterozygous when ≥3 variant reads and VAF 0.15– 0.85; homozygous variant when VAF ≥0.85. Reads were summed across the samples of each person. A variant was considered covered when depth was ≥10 in at least half of samples. Allelic balance was tested in each heterozygous carrier with ≥30 reads by a two-sided binomial test against 0.5, and P values were corrected across all 65 tests by the Benjamini–Hochberg procedure^46^; a VAF of about 0.47 reflects the usual RNA reference bias^37^. The power of each test was computed from its own read depth as the probability, under a true variant allele fraction of 0.25 or 0.33, of falling in the rejection region of the two-sided exact binomial test at α = 0.05. Clinical data (diagnosis, family history, onset site and age, known mutations) were joined from the consortium metadata.

### Minigene splicing assay

Genomic fragments spanning each variant exon with flanking introns were amplified from human genomic DNA and cloned into pSpliceExpress^13^, which was a gift from Stefan Stamm (Addgene plasmid # 32485; https://www.addgene.org/32485/; RRID: Addgene_32485), by Gateway recombination (BP recombination into pDONR221, sequence verification, site-directed mutagenesis, LR recombination into pSpliceExpress). Variant constructs were generated by site-directed mutagenesis and verified by Sanger sequencing. HEK293T cells (2 × 10⁵ per well, six-well format) were transfected 24 h after seeding with 2 μg of plasmid per well, using Lipofectamine 3000 (Thermo Fisher Scientific) according to the supplier’s protocol. Total RNA was isolated 48 h later with the RNeasy Mini Kit (Qiagen, Cat. 74104), including on-column DNase I digestion to remove residual genomic DNA. RNA was reverse-transcribed using pSE-Exon3-Rev (5′-TTGAAGGACACTCTGCCATCAC-3′) as a gene-specific primer to selectively enrich pSpliceExpress cDNA, and amplified with SD6 (5′-TCTGAGTCACCTGGACAACC-3′) and pSE-Exon3-Rev. Percent spliced in (PSI) = included / (included + skipped) × 100 from band intensities; three biological replicates; unpaired two-sided Student’s t-test.

### Alzheimer’s disease cohort

Fusiform gyrus RNA-seq from GSE125583 (289 donors; 219 Alzheimer’s disease, 70 controls; one sample per donor) was aligned with STAR to GRCh38.p14 with GENCODE v44 and genotyped at the 344 sites exactly as described above. Carrier frequencies were compared with the NYGC cohort for variants with ≥10 reads in at least 100 people in each cohort.

### Population frequency and exon position

Allele frequencies were retrieved for all 344 variants from gnomAD v4^47^ through its GraphQL interface (730,947 exomes; allele number up to 1,461,894 on autosomes and 1,098,229 on the X chromosome). The higher of the exome and genome frequencies was used. Variants absent from gnomAD, and those present with no observed alleles after quality filtering, were assigned a frequency of zero; at the maximum allele number this corresponds to a 95% upper bound of 2.1 × 10⁻⁶ (rule of three). Both groups compared are ClinVar variants of uncertain or conflicting significance in the same 21 genes and were therefore ascertained in the same way. CpG transitions were defined on the transcript strand as C>T with a 3ʹ G, or G>A with a 5ʹ C. The distance from each variant to the nearest exon boundary was computed on the exons of its MANE Select transcript (GENCODE v44); exon-position analyses were restricted to internal exons. Group comparisons of allele frequency are one-sided Mann-Whitney U tests and comparisons of absence are Fisher’s exact tests.

### Statistics and reproducibility

Correlations are Spearman’s ρ. Allelic-balance tests use a two-sided binomial null at 0.5; multiple tests were corrected by the Benjamini–Hochberg procedure. Allele-frequency comparisons between SpliceAI groups use a one-sided Mann-Whitney U test; comparisons of absence rates use Fisher’s exact test, with the directionality stated for each test where applied. Carrier counts are descriptive; no association test between ALS and controls was performed because carrier numbers are small and the case–control ratio differs between sample sets.

### LLM use disclosure

Claude (Anthropic) was used to resolve coding bugs and syntax errors, configure the analysis pipeline on the HPC system, prepare figures in R, and proofread the manuscript. Grammarly was used to check spelling, punctuation and grammar. All scientific content, data analysis and conclusions are the authors’ own. All AI-suggested edits were reviewed and accepted or rejected by the authors; the authors take full responsibility for the accuracy and completeness of the published work.

## Data availability

The 344 scored variants with ClinVar accessions, coordinates, all axis scores, gnomAD v4 frequencies and exon positions are provided as Supplementary Data 1, and the ClinVar SNV counts underlying Fig. 1 as Supplementary Data 2; both are deposited at Zenodo (https://doi.org/10.5281/zenodo.24492219). Per-variant RNA genotyping summaries are provided in Supplementary Table 3. Individual-level genotypes and clinical data derived from the NYGC ALS Consortium are available from the consortium under its data-access terms. ClinVar, MANE, miRBase and gnomAD data are publicly available.

## Code availability

Scripts for curation and scoring (syn_recheck.py), RNA structure windows (extract_windows.py), RNA-based genotyping (SYN_02_rna_genotype_recheck.R), the sample-identity check (SYN_03_sample_identity.R), population-frequency retrieval (gnomad_lookup.py) and exon-position analysis (exon_distance.py) are available at https://github.com/Rajeevee/ALS-synonymous-variants.

## Acknowledgements

The authors thank the RGCB Darwin HPC facility for computational resources, and Dr Jamshaid Ali and Dr Sivakumar K. C. for assistance with the facility. The NYGC ALS Consortium and its donors are thanked for making the RNA-seq data available. This work was supported by the Ramalingaswami Re-entry Fellowship of the Department of Biotechnology, Government of India (BT/RLF/Re-entry/25/2020) and by intramural funding from the Biotechnology Research and Innovation Council (BRIC)–Rajiv Gandhi Centre for Biotechnology (RGCB) to R.S. U.B.S. is supported by a CSIR-UGC Senior Research Fellowship. The authors thank Dr Beena Pillai, Director, BRIC-RGCB, and Prof. Chandrabhas Narayana, former Director of BRIC-RGCB, for institutional support. Dr Rakesh S. Laishram and Dr Moumita Srivastava are thanked for providing reagents and resources for the minigene splicing assay.

## Author contributions

R.S. conceived the study, performed the computational analyses and experiments, interpreted the results and wrote the manuscript. UBS conducted the data collection, cloning and wet-lab experiments, and contributed to manuscript preparation. DKM helped perform the wet-lab experiments. KR helped with data interpretation and discussion of the results.

## Competing interests

The authors declare no competing interests.

## Ethics statement

No new human subjects were recruited for this study. NYGC ALS Consortium RNA-seq data were obtained from a previously published dataset and used in accordance with the terms of the consortium’s data-access agreement. All analyses were performed on de-identified, aggregate-level data; no individual-level genotype or clinical information is reported or deposited.

## Supplementary information

**Supplementary Fig. 1.**
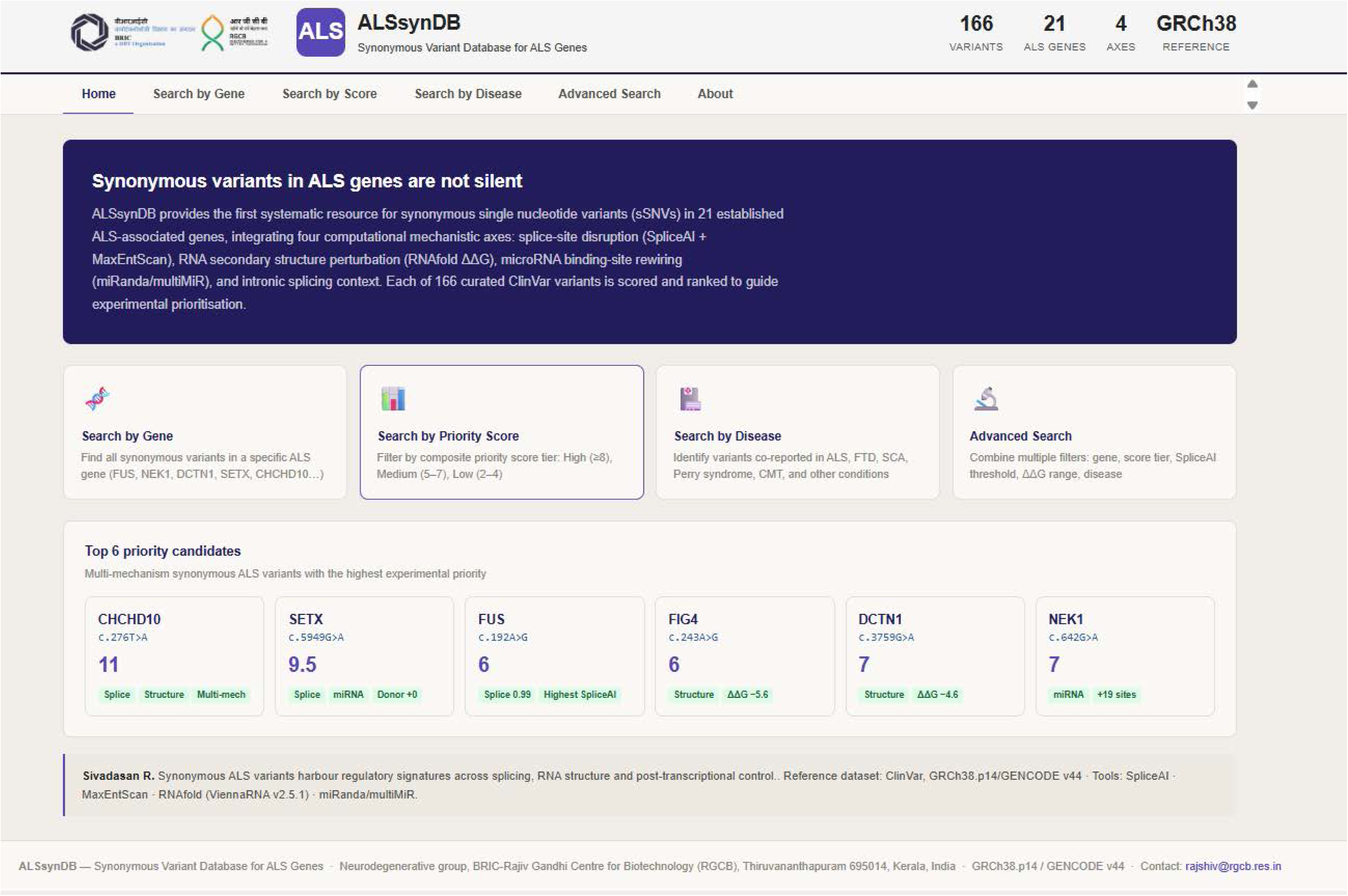
| ALSsynDB web resource screenshot; update to the 344-variant set.

**Supplementary Fig. 2.**
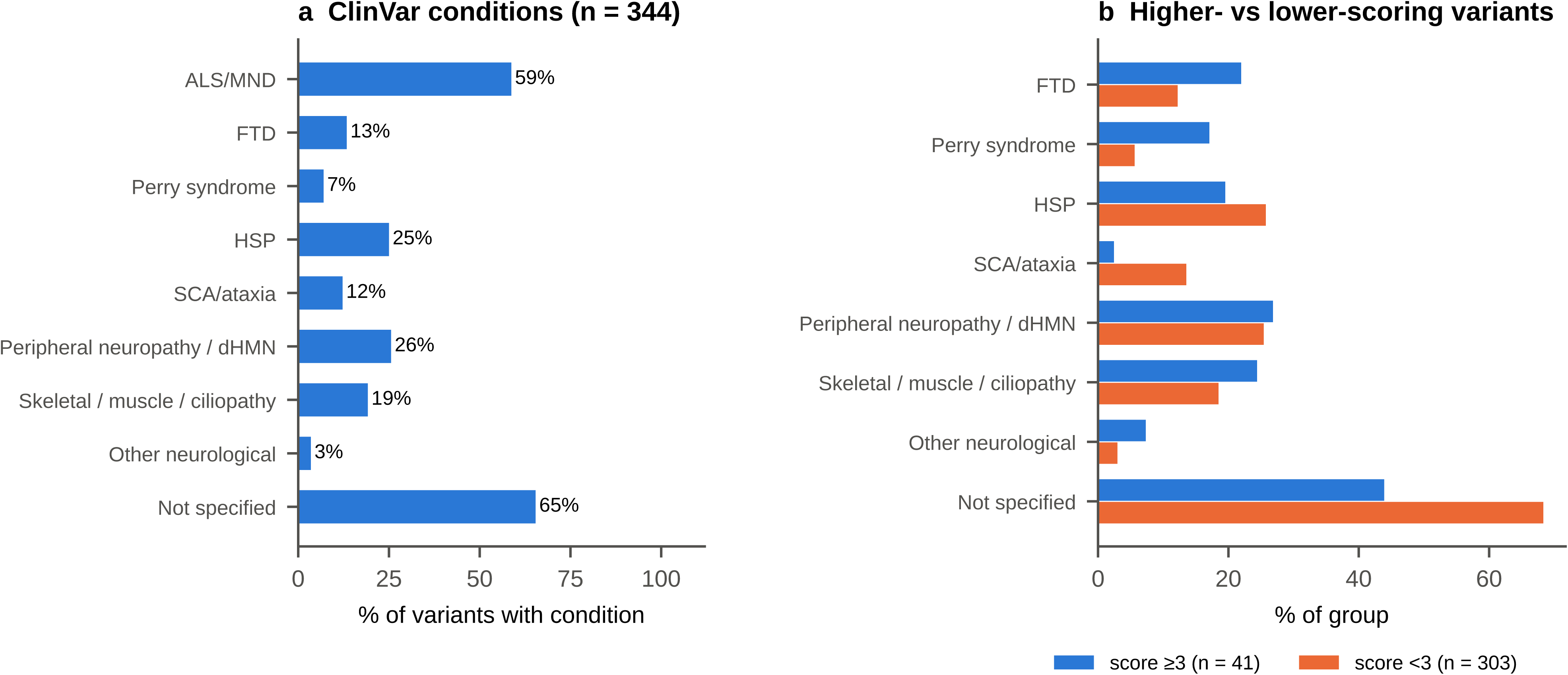
| Conditions reported in ClinVar for the 344 variants. (a) Percentage of variants reported for each condition category. Hereditary spastic paraplegia includes infantile-onset ascending hereditary spastic paralysis (ALS2). (b) Category frequency among medium– and high-tier variants (score ≥3, n = 41) versus the rest (n = 303). (c) Variants grouped by the onset of the conditions they are reported for. (d) The named conditions themselves, coloured by onset. (e) Inheritance of the reported conditions. Onset and inheritance were assigned per condition term; the assignments are listed in Supplementary Table 6.

**Supplementary Fig. 3.**
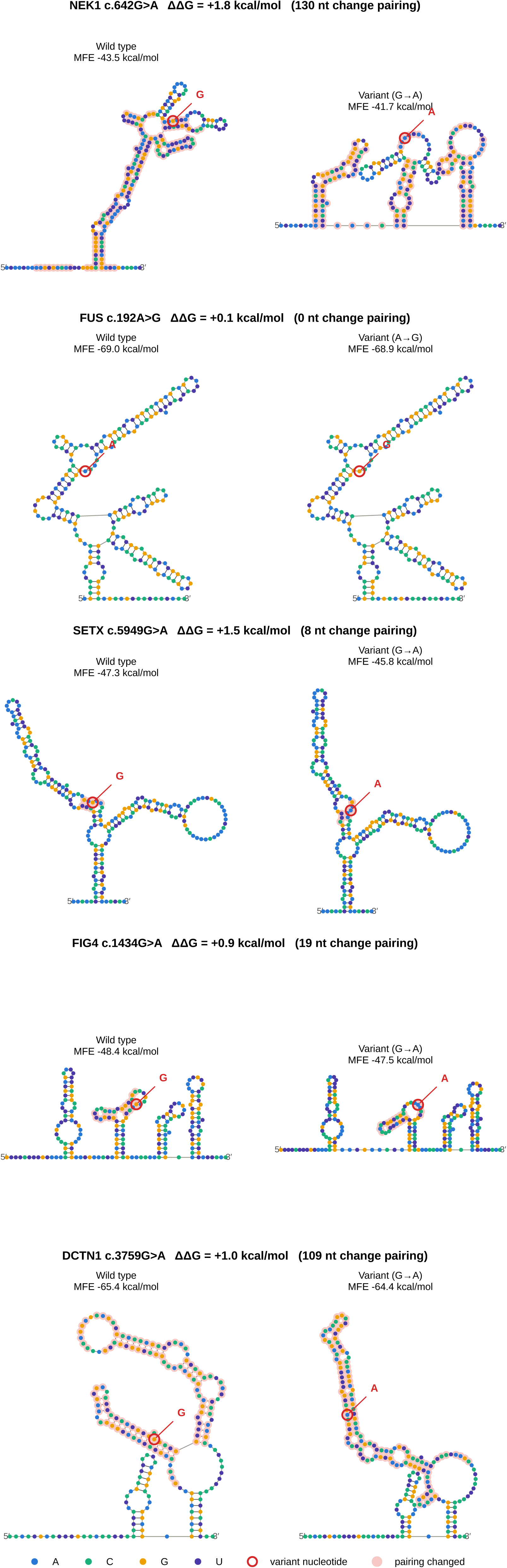
| Wild-type and variant mRNA structures for NEK1 c.642G>A, FUS c.192A>G, SETX c.5949G>A, FIG4 c.1434G>A and DCTN1 c.3759G>A. Nucleotides are coloured by base and the variant nucleotide is circled in red.

**Supplementary Fig. 4.**
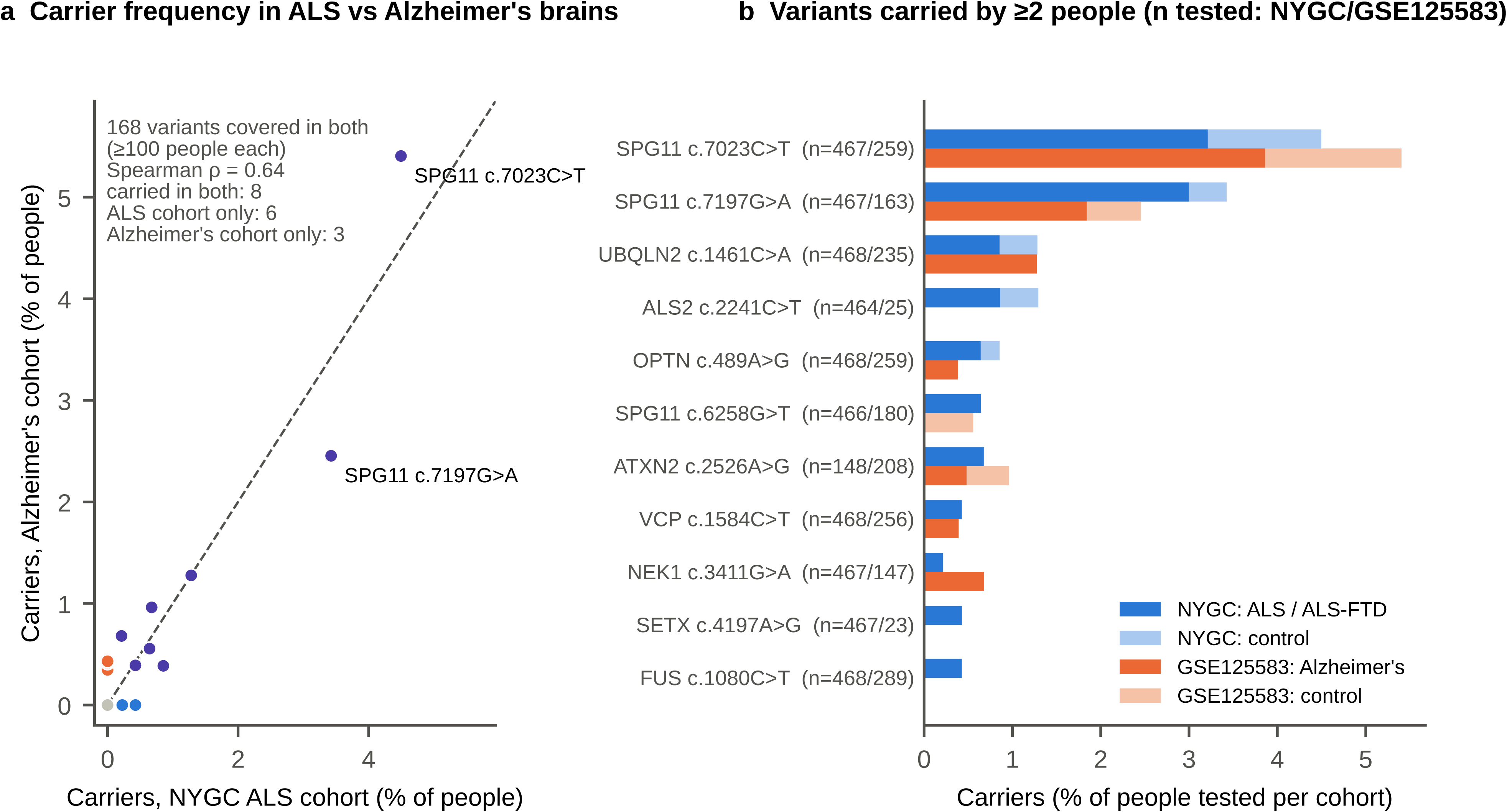
| Synonymous variants in Alzheimer’s disease brains (GSE125583, 289 people). (a) Carrier frequency per variant in the ALS cohort versus the Alzheimer’s cohort for 168 variants covered in ≥100 people in both (violet, carried in both; blue, ALS cohort only; orange, Alzheimer’s cohort only; dashed line, equal frequency). (b) Carrier frequency by cohort and diagnosis for all variants carried by at least two people.

**Supplementary Fig. 5.**
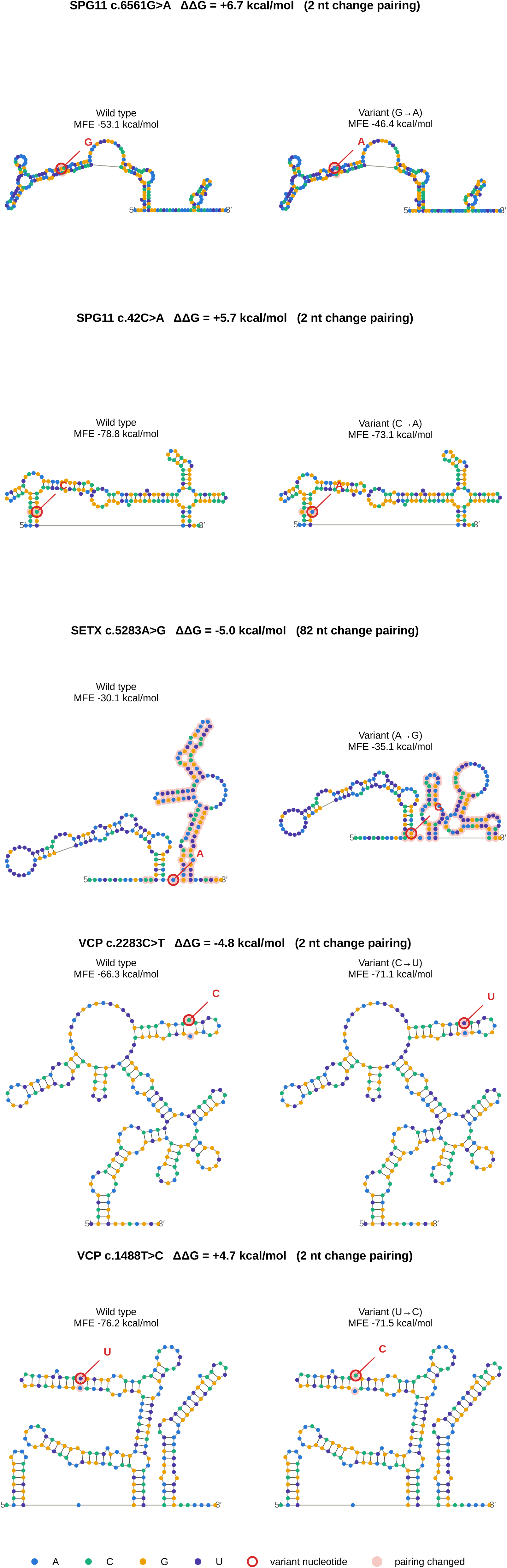
| Wild-type and variant minimum-free-energy structures for the five variants with the largest |ΔΔG|, drawn as in Supplementary Fig. 3. Only SETX c.5283A>G refolds a large part of the window; in the other four a single base pair changes within an otherwise unchanged stem.

Supplementary Table 1 | All carriers (one row per person and variant) with read counts, VAF, allelic-balance P and q values and clinical data.

Supplementary Table 2 | Variants per gene in the current analysis (344) and in the earlier extraction (210), with the non-synonymous entries excluded and a per-variant comparison of scores.

Supplementary Table 3 | Per-variant RNA coverage, carrier counts (per person) and pooled VAF for all 344 variants.

Supplementary Table 4 | Sample-identity check: sample-to-person assignment and all sample pairs with genotype concordance ≥0.90.

Supplementary Table 5 | Alzheimer’s cohort (GSE125583): per-variant coverage and carriers, and heterozygous carriers with allelic-balance tests.

Supplementary Table 6 | The 64 distinct ClinVar condition terms reported for the 344 variants, with the number of variants reporting each, and the onset class and inheritance assigned to it.

Supplementary Data 1 | Scores for all 344 variants, with gnomAD v4 allele frequencies, exon index and distance to the nearest exon boundary.

Supplementary Data 2 | ClinVar SNV counts by consequence and class (Fig. 1a–c).

## Notes

### Competing Interest Statement

The authors have declared no competing interest.

### Clinical Trial

NA

### Author Declarations

The study used ONLY openly available human data. No new human subjects were recruited for this study. NYGC ALS Consortium RNA-seq data were obtained from a previously published dataset and used in accordance with the terms of the consortium's data-access agreement. All analyses were performed on de-identified, aggregate-level data; no individual-level genotype or clinical information is reported or deposited.

